# Recurrence-associated risk factors in Merkel cell carcinoma and assessing benefit of postoperative radiation: a study of 359 pathologically node-negative patients

**DOI:** 10.64898/2026.12.23.26371361

**Authors:** Peter Y. Ch’en, Ningxin Ma, Aubriana McEvoy, Daniel S. Hippe, Jack Kollings, Marcus Curlin, Ben Gratz, Tomas Bencomo, Meliea Chiu, Tomoko Akaike, Katherine M. Jackson, Kent Wallner, Paul Nghiem, Lisa C. Zaba

## Abstract

**Background:** The role of adjuvant radiation (aRT) in node-negative Merkel cell carcinoma (MCC) is contested: experts estimate local recurrence after surgical monotherapy ranges from 2% to over 10%. National guidelines for aRT list five risk factors, but their impact on recurrence remains unclear.

**Objective:** Evaluate the association of risk factors, aRT, and recurrence in pathologically node-negative MCC across three academic centers.

**Methods:** Analysis of patients with MCC treated with surgery±aRT. Risk of first recurrence was estimated using time-varying Cox models adjusted for age, sex, institution, and risk factors.

**Results:** Among 359 patients, aRT was associated with 87% lower hazard of local recurrence (adjusted hazard ratio 0.13, 95% confidence interval 0.03-0.59; 148 surgery alone, 211 surgery+aRT). Three-year absolute local recurrence risk was 7.3% with surgical monotherapy vs. 1.2% with aRT (adjusted, p=0.007, number needed to treat 17). Tumor >1 cm, immunosuppression, positive margins, and head/neck primary each trended toward higher recurrence risk.

**Limitations:** Retrospective analysis.

**Conclusions:** In node-negative MCC, aRT was associated with 87% lower hazard of local recurrence. While 4 of 5 NCCN risk factors (except lymphovascular invasion) trended toward higher recurrence risk, none independently predicted local recurrence. These findings highlight the need for prospective studies to optimize aRT usage.

**Capsule Summary:** • Experts disagree on when postoperative radiation is indicated for Merkel cell carcinoma that does not involve lymph nodes.

• Among 359 such patients, postoperative radiation was associated with lower 3-year local recurrence (1.2% vs. 7.3%; number needed to treat 17); most risk factors (except lymphovascular invasion) trended toward higher recurrence risk.

## Introduction

Merkel cell carcinoma (MCC) is a neuroendocrine skin cancer with rapidly rising incidence.^1^ Patients are typically older adults, frequently with significant comorbidity or immunosuppression. Approximately 40% of all patients recur within 3 years.^2^ Even in pathologically node-negative disease, recurrence is common: 11% of patients with pathologic stage I MCC recur within one year of definitive treatment. Recently reported local recurrence rates after surgery for stage I-II MCC range from 2-36%, compared to approximately 1.3-8.8% for stage I-II melanoma, 3-8% for cutaneous squamous cell carcinoma, and 2-4.4% for basal cell carcinoma.^2–9^

Adjuvant radiotherapy (aRT) to the primary tumor bed after surgery is commonly used to reduce local recurrence in MCC, yet its role remains contested.^4,10^ Several single-institution studies and a meta-analysis have shown that aRT is associated with improved local control compared to surgery alone, and national registry data have demonstrated improved overall survival with aRT in stage I-II disease.^11–14^ However, local recurrence without aRT has been reported to be as low as 2%, calling into question its routine use.^3,4,15,16^ This variation likely reflects differences in how studies define local recurrence, margins, and risk factors, and in patient selection and follow-up. Recent estimates by MCC experts of the frequency of local recurrence after surgical monotherapy range from <2% to >10%, and use of aRT varies widely across institutions.^17^

In pathologically node-negative disease, local recurrence is the treatment failure most directly addressed by aRT. Once MCC involves the nodes, distant metastasis becomes the predominant risk and the incremental value of local control at the primary site is harder to discern.^2^

The National Comprehensive Cancer Network (NCCN) lists five risk factors to guide the decision to radiate for localized MCC: primary tumor size >1 cm, head and neck primary, profound immunosuppression, lymphovascular invasion (LVI), and positive surgical margins.^18^ Guidelines support aRT when one or more of these factors is present, yet their derivation was mostly from expert consensus and analogous cutaneous malignancies rather than MCC-specific recurrence data.^18^ Their relative contribution to recurrence risk is not well defined, and to our knowledge they have not been systematically evaluated as predictors of recurrence of MCC.

Therefore, we assembled a three-institution retrospective cohort of patients with pathologically node-negative stage I-II MCC who received surgery ± aRT. We investigated the association of aRT with local/regional/distant recurrence and evaluated each NCCN risk factor as a recurrence predictor.

## Materials and Methods

We performed a retrospective cohort study of patients with node-negative (American Joint Committee on Cancer 8th edition, pathologic stage I-II) MCC who underwent primary tumor excision ± aRT at three academic centers (University of Washington/Fred Hutch Cancer Center (UW), Stanford University, and Washington University in St. Louis (WashU)) from 2002-2025. Patients were excluded if they received any adjuvant systemic therapy or if any of the five NCCN risk factors were unknown. Each institutional review board approved the study.

### Treatment and risk factors

aRT was defined as radiotherapy to the primary tumor bed delivered after excision and before any recurrence. The five NCCN risk factors were recorded as binary variables: primary tumor >1 cm in greatest diameter, head and neck primary site, profound immunosuppression at diagnosis (e.g., solid organ transplant, hematologic malignancy, HIV, chronic immunosuppressive medication), LVI, and positive surgical margins. Gross surgical margin was categorized as ≤1 cm (narrow) or >1 cm (wide).

### Outcomes

The primary outcome was first local recurrence, defined as a cutaneous biopsy-proven MCC lesion either within 2 cm of the excision scar and primary surgical bed, or within the estimated aRT field if applicable. Secondary outcomes were first regional recurrence (draining nodal basin or in-transit), first distant recurrence (beyond the draining nodal basin), and any first recurrence (local, regional, or distant recurrence). Time was measured from day of surgery to first recurrence, death, or last follow-up. For any recurrence, death without prior recurrence was treated as a competing event. For each recurrence subtype, death and a first recurrence of a different subtype were treated as competing events; when both occurred on the same date, the target recurrence was counted.

### Patients with local recurrence

Two independent reviewers re-examined the medical records of patients with local recurrence to verify recurrence status and abstract primary tumor characteristics, time to recurrence, treatment of the recurrence, and subsequent disease events. For literature context, we summarized local recurrence rates from MCC studies reporting surgery alone and surgery with aRT outcomes separately.

### Statistical analysis

Analyses were restricted to patients with complete data on all adjusting covariates and, for those receiving aRT, a radiation initiation date. Baseline characteristics were compared between treatment groups using Pearson’s chi-squared test for categorical variables and the Wilcoxon rank-sum test for continuous variables. To account for risk differences between groups, propensity scores for receipt of aRT were estimated by logistic regression including age, sex, treating institution, and the five NCCN risk factors, and then used to derive inverse probability of treatment weights (IPTW) targeting the average treatment effect. Covariate balance was assessed with absolute standardized mean differences, with values <0.1 indicating adequate balance. IPTW-adjusted cumulative incidence functions (CIFs) accounting for competing events were estimated by treatment group and displayed as one minus CIF.

Associations of aRT and risk factors with each recurrence outcome were estimated with cause-specific Cox proportional hazards models in which aRT was a time-varying covariate, changing from 0 to 1 at the start of radiation to address immortal time bias. Models included aRT, the five NCCN risk factors, age, sex, and treating institution. Due to few events in some groups, local recurrence models used Firth’s penalized likelihood Cox regression; all other models used ordinary Cox regression. The 3-year absolute risks were estimated using time-varying cause-specific Cox models, accounting for competing events under two hypothetical treatment strategies: surgery alone and surgery followed by aRT at 43 days (the observed median time to aRT initiation). Predicted risks were averaged over the analytic cohort. Standard errors for the adjusted absolute risk difference were estimated using 5,000 patient-level bootstrap samples stratified by treating institution. Confidence intervals and p-values were calculated using the Wald method. The number needed to treat was the reciprocal of the 3-year adjusted absolute risk difference for local recurrence. Two-sided p<0.05 was considered statistically significant. Analyses were performed in R 4.6.1.

## Results

Of 359 patients with node-negative MCC, 148 (41%) were treated with surgical monotherapy and 211 (59%) with surgery plus aRT (**Table 1**, **Supplemental Figure 1**). aRT use differed by institution: 67% (173/257) at UW, 68% (15/22) at Stanford, and 29% (23/80) at WashU (p<0.001). Patients who received aRT were younger (median 70 vs. 71 years, p=0.031) and more often had pathologic stage II disease (31% vs. 14%, p<0.001), a primary tumor >1 cm (55% vs. 37%, p<0.001), and LVI (29% vs. 16%, p=0.005). Sex, head and neck location, profound immunosuppression, positive pathologic margins, and surgical margin width did not differ significantly between groups. Overall, 306 patients (85%) had at least one NCCN risk factor and 53 (15%) had none (**Supplemental Figure 2**). Median follow-up of survivors was 6.1 years (interquartile range 2.4-10.4).

**Table 1.**
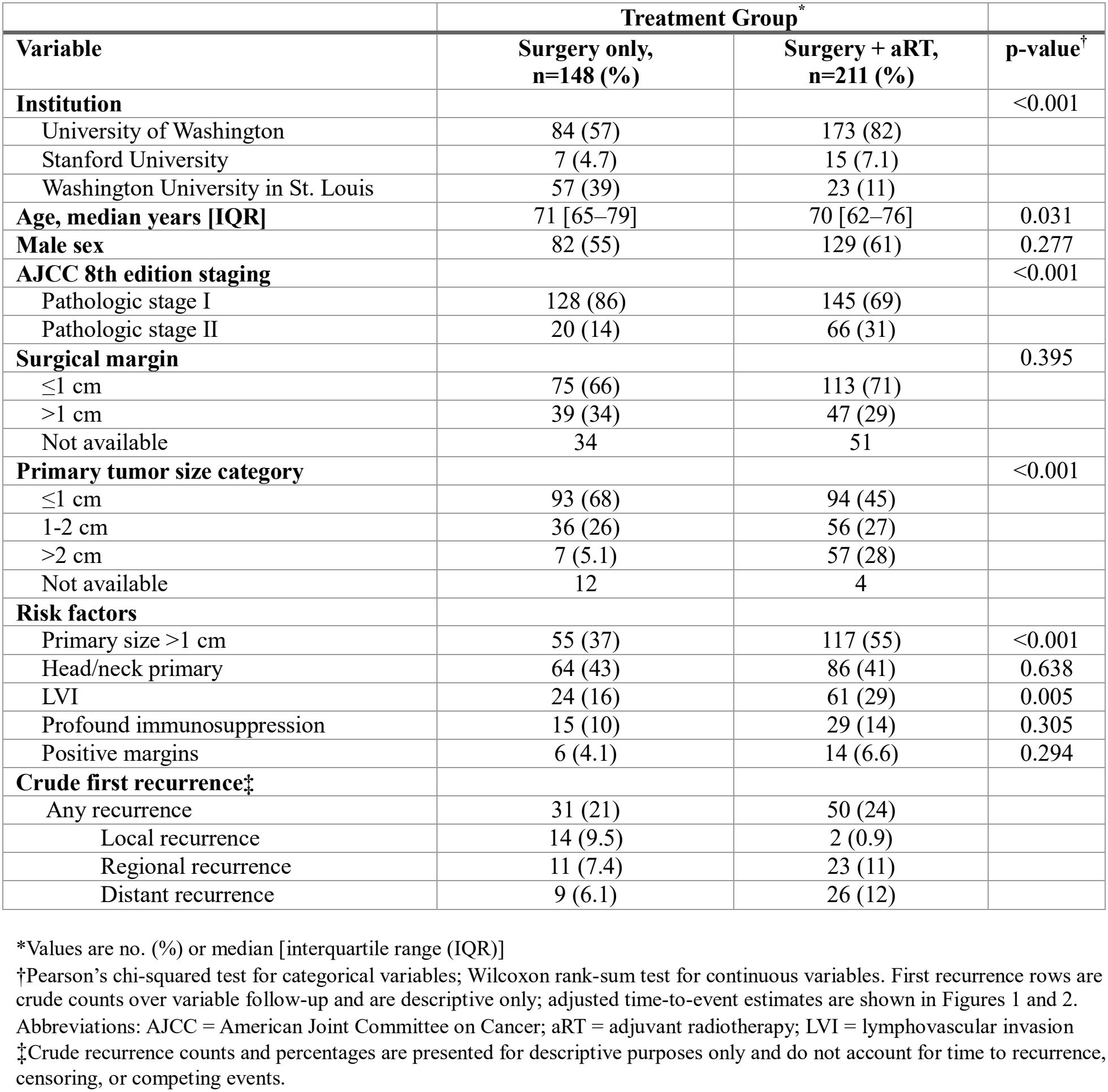
Baseline patient and tumor characteristics (N=359)

### Association of aRT with recurrence

MCC recurrence (local, regional, or distant) occurred in 81 patients (23%) at similar crude rates after surgery alone and with aRT (21% vs. 24%; **Table 1**). However, local recurrence was less frequent with aRT (0.9% vs. 9.5%; **Table 1**) and distant recurrence was more frequent with aRT (12% vs. 6.1%; **Table 1**). After adjustment, aRT was associated with an 87% lower hazard of local recurrence (adjusted hazard ratio [aHR] 0.13, 95% confidence interval [CI] 0.03-0.59; **Figure 1**, **Figure 2**). The 3-year adjusted absolute risk of local recurrence was 1.2% with aRT vs. 7.3% without aRT (risk difference -6.1%, 95% CI -10.5% to -1.7%, p=0.007; number needed to treat 17). Compared with surgery alone, aRT was associated with aHRs of 1.62 (95% CI 0.72-3.68) for regional recurrence, 2.34 (95% CI 1.10-5.00) for distant recurrence, and 1.23 (95% CI 0.74-2.04) for any recurrence. Local recurrence rates in our cohort fall within the ranges reported in modern series (1.8-36% after surgery alone; 0-12% with aRT), although estimation methods varied across studies (**Table 2**).

**Figure 1.**
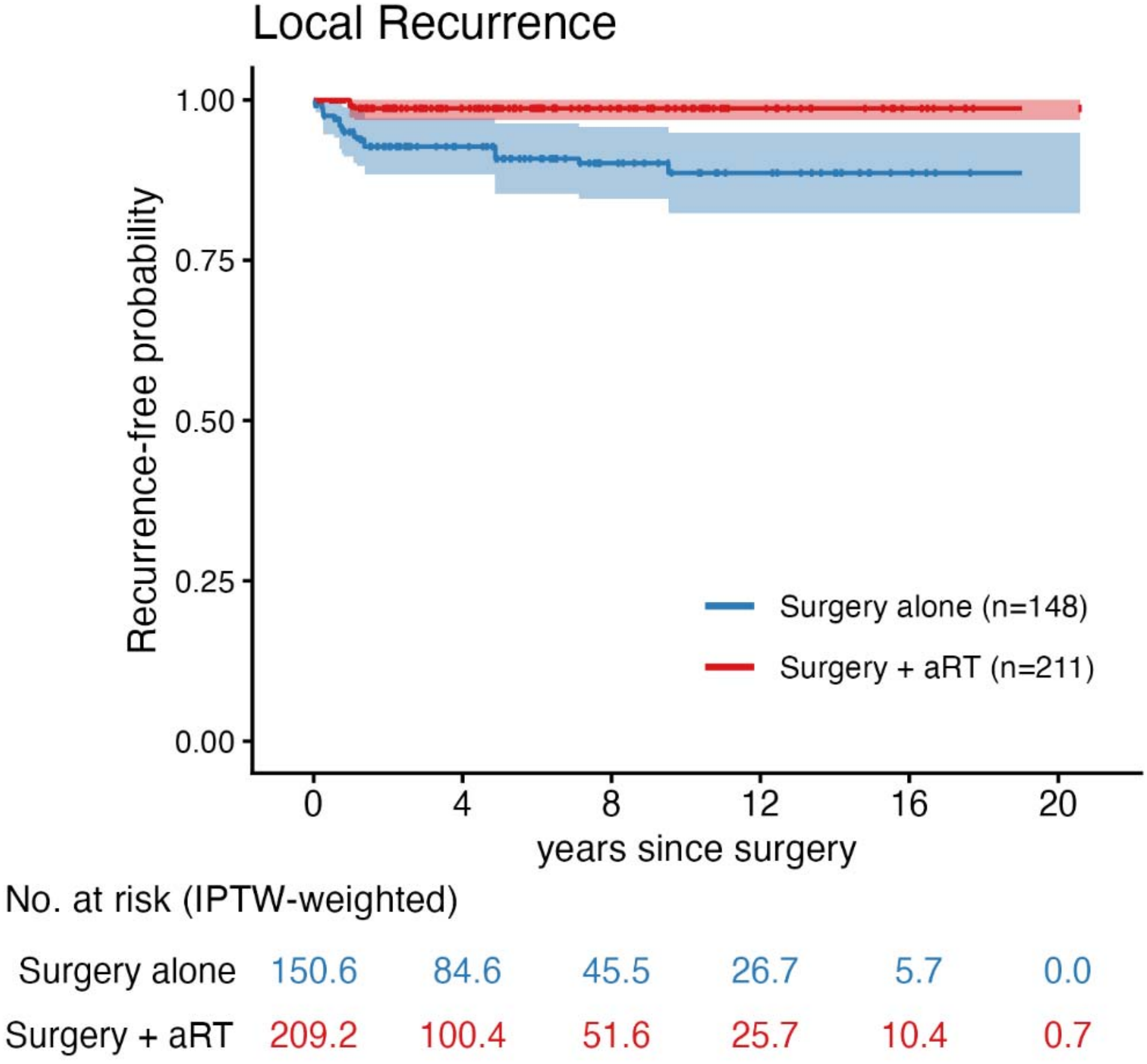
IPTW-weighted local recurrence-free survival comparing surgery only and surgery + adjuvant radiotherapy groups

**Figure 2.**
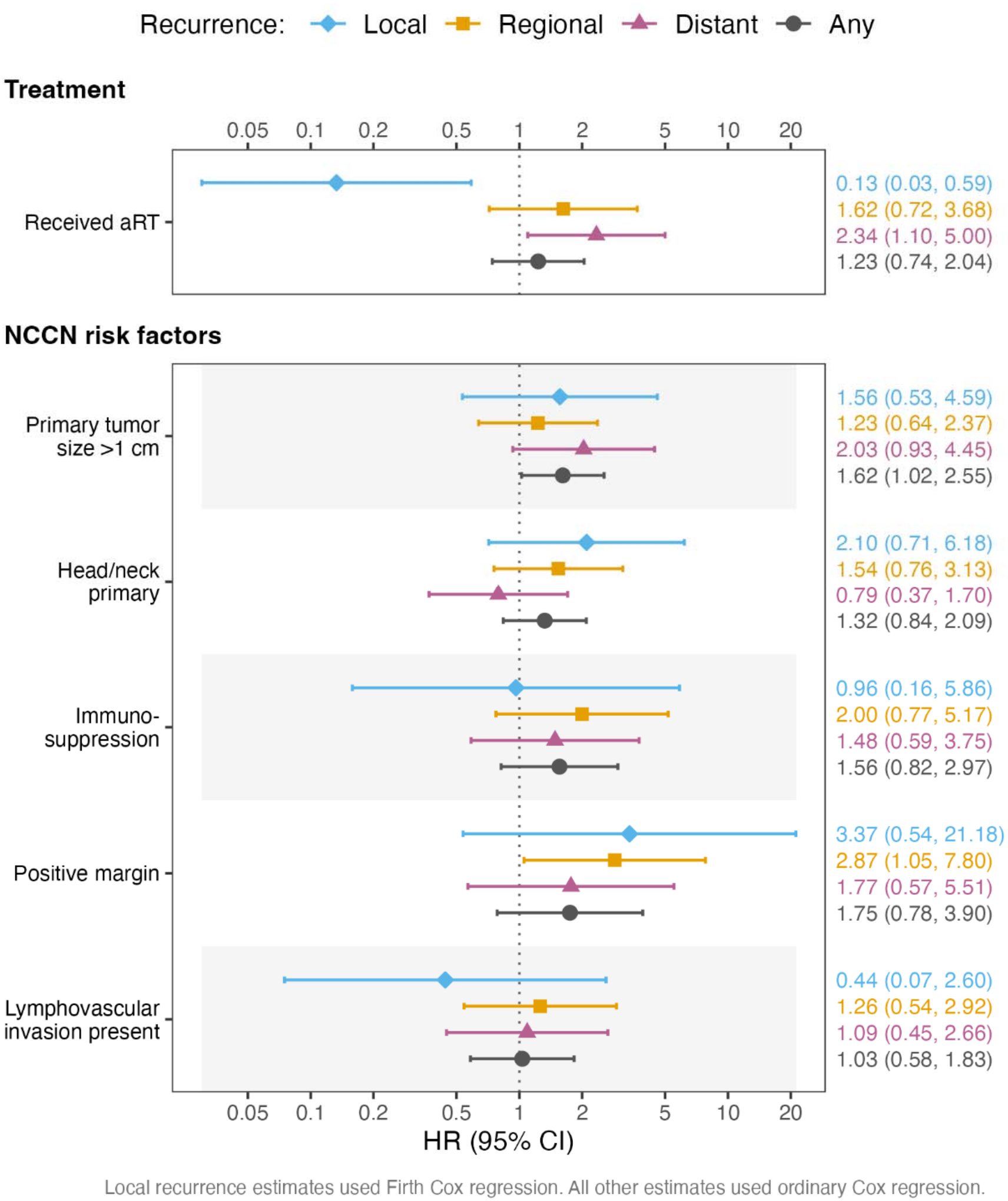
Adjusted association of adjuvant radiotherapy (aRT) and individual National Comprehensive Cancer Network (NCCN) risk factors with local, regional, distant, and any Merkel cell carcinoma recurrence

**Table 2.**
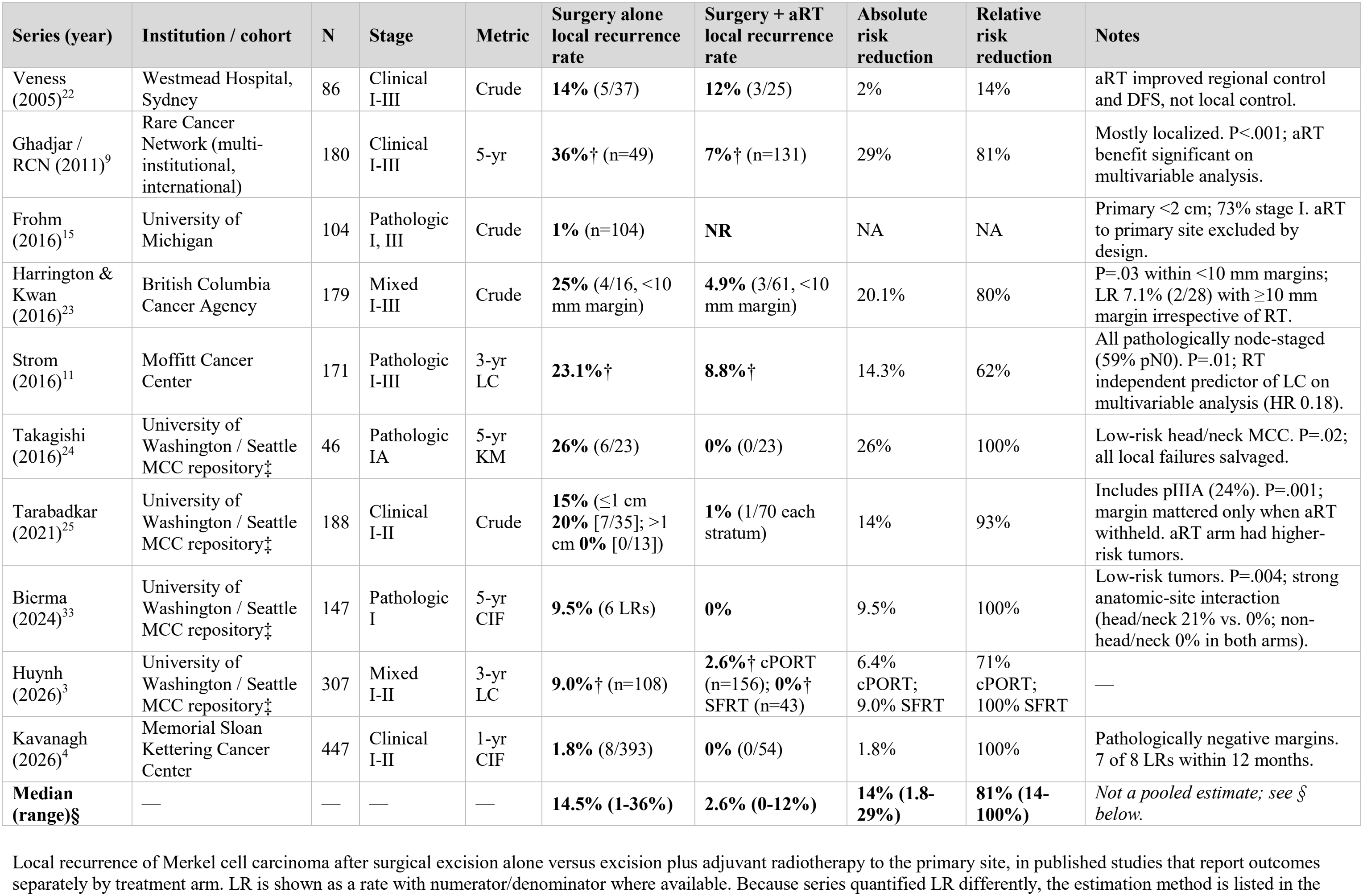
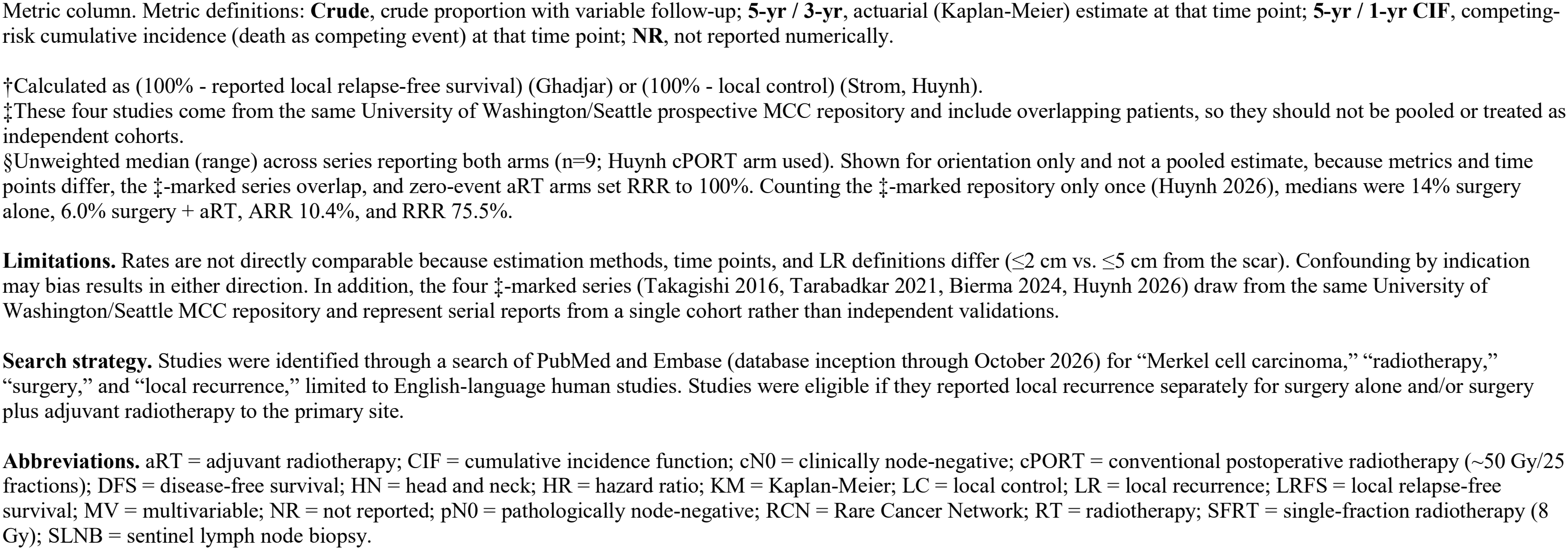
Local recurrence in Merkel cell carcinoma by treatment modality (surgery alone vs. surgery + adjuvant radiotherapy to the primary site)

| **Series (year)** | **Institution / cohort** | **N** | **Stage** | **Metric** | **Surgery alone local recurrence rate** | **Surgery + aRT local recurrence rate** | **Absolute risk reduction** | **Relative risk reduction** | **Notes** |
|---|---|---|---|---|---|---|---|---|---|
| Veness (2005)<sup>22</sup> | Westmead Hospital, Sydney | 86 | Clinical<br>I-III | Crude | **14%** (5/37) | **12%** (3/25) | 2% | 14% | aRT improved regional control and DFS, not local control. |
| Ghadjar / RCN (2011)<sup>9</sup> | Rare Cancer Network (multi-institutional, international) | 180 | Clinical<br>I-III | 5-yr | **36%†** (n=49) | **7%†** (n=131) | 29% | 81% | Mostly localized. P<.001; aRT benefit significant on multivariable analysis. |
| Frohm (2016)<sup>15</sup> | University of Michigan | 104 | Pathologic<br>I, III | Crude | **1%** (n=104) | **NR** | NA | NA | Primary <2 cm; 73% stage I. aRT to primary site excluded by design. |
| Harrington & Kwan (2016)<sup>23</sup> | British Columbia Cancer Agency | 179 | Mixed<br>I-III | Crude | **25%** (4/16, <10 mm margin) | **4.9%** (3/61, <10 mm margin) | 20.1% | 80% | P=.03 within <10 mm margins; LR 7.1% (2/28) with ≥10 mm margin irrespective of RT. |
| Strom (2016)<sup>11</sup> | Moffitt Cancer Center | 171 | Pathologic<br>I-III | 3-yr LC | **23.1%†** | **8.8%†** | 14.3% | 62% | All pathologically node-staged (59% pN0). P=.01; RT independent predictor of LC on multivariable analysis (HR 0.18). |
| Takagishi (2016)<sup>24</sup> | University of Washington / Seattle MCC repository‡ | 46 | Pathologic<br>IA | 5-yr KM | **26%** (6/23) | **0%** (0/23) | 26% | 100% | Low-risk head/neck MCC. P=.02; all local failures salvaged. |
| Tarabadkar (2021)<sup>25</sup> | University of Washington / Seattle MCC repository‡ | 188 | Clinical<br>I-II | Crude | **15%** (≤1 cm **20%** [7/35]; >1 cm **0%** [0/13]) | **1%** (1/70 each stratum) | 14% | 93% | Includes pIIIA (24%). P=.001; margin mattered only when aRT withheld. aRT arm had higher-risk tumors. |
| Bierma (2024)<sup>33</sup> | University of Washington / Seattle MCC repository‡ | 147 | Pathologic<br>I | 5-yr CIF | **9.5%** (6 LRs) | **0%** | 9.5% | 100% | Low-risk tumors. P=.004; strong anatomic-site interaction (head/neck 21% vs. 0%; non-head/neck 0% in both arms). |
| Huynh (2026)<sup>3</sup> | University of Washington / Seattle MCC repository‡ | 307 | Mixed<br>I-II | 3-yr LC | **9.0%†** (n=108) | **2.6%†** cPORT (n=156); **0%†** SFRT (n=43) | 6.4% cPORT; 9.0% SFRT | 71% cPORT; 100% SFRT | — |
| Kavanagh (2026)<sup>4</sup> | Memorial Sloan Kettering Cancer Center | 447 | Clinical<br>I-II | 1-yr CIF | **1.8%** (8/393) | **0%** (0/54) | 1.8% | 100% | Pathologically negative margins. 7 of 8 LRs within 12 months. |
| **Median (range)§** | — | — | — | — | **14.5% (1-36%)** | **2.6% (0-12%)** | **14% (1.8-29%)** | **81% (14-100%)** | *Not a pooled estimate; see § below.* |

Local recurrence of Merkel cell carcinoma after surgical excision alone versus excision plus adjuvant radiotherapy to the primary site, in published studies that report outcomes separately by treatment arm. LR is shown as a rate with numerator/denominator where available. Because series quantified LR differently, the estimation method is listed in the Metric column. Metric definitions: **Crude**, crude proportion with variable follow-up; **5-yr / 3-yr**, actuarial (Kaplan-Meier) estimate at that time point; **5-yr / 1-yr CIF**, competing-risk cumulative incidence (death as competing event) at that time point; **NR**, not reported numerically.
†Calculated as (100% - reported local relapse-free survival) (Ghadjar) or (100% - local control) (Strom, Huynh).
‡These four studies come from the same University of Washington/Seattle prospective MCC repository and include overlapping patients, so they should not be pooled or treated as independent cohorts.
§Unweighted median (range) across series reporting both arms (n=9; Huynh cPORT arm used). Shown for orientation only and not a pooled estimate, because metrics and time points differ, the ‡-marked series overlap, and zero-event aRT arms set RRR to 100%. Counting the ‡-marked repository only once (Huynh 2026), medians were 14% surgery alone, 6.0% surgery + aRT, ARR 10.4%, and RRR 75.5%.
**Limitations.** Rates are not directly comparable because estimation methods, time points, and LR definitions differ (≤2 cm vs. ≤5 cm from the scar). Confounding by indication may bias results in either direction. In addition, the four ‡-marked series (Takagishi 2016, Tarabadkar 2021, Bierma 2024, Huynh 2026) draw from the same University of Washington/Seattle MCC repository and represent serial reports from a single cohort rather than independent validations.
**Search strategy.** Studies were identified through a search of PubMed and Embase (database inception through October 2026) for “Merkel cell carcinoma,” “radiotherapy,” “surgery,” and “local recurrence,” limited to English-language human studies. Studies were eligible if they reported local recurrence separately for surgery alone and/or surgery plus adjuvant radiotherapy to the primary site.
**Abbreviations.** aRT = adjuvant radiotherapy; CIF = cumulative incidence function; cN0 = clinically node-negative; cPORT = conventional postoperative radiotherapy (~50 Gy/25 fractions); DFS = disease-free survival; HN = head and neck; HR = hazard ratio; KM = Kaplan-Meier; LC = local control; LR = local recurrence; LRFS = local relapse-free survival; MV = multivariable; NR = not reported; pN0 = pathologically node-negative; RCN = Rare Cancer Network; RT = radiotherapy; SFRT = single-fraction radiotherapy (8 Gy); SLNB = sentinel lymph node biopsy.

### NCCN risk factors and recurrence

Larger tumor size (>1 cm) was associated with a higher risk of any recurrence (aHR 1.62, 95% CI 1.02-2.55; **Figure 2**). Positive margins carried a higher risk of regional recurrence (aHR 2.87, 95% CI 1.05-7.80; **Figure 2**). For local recurrence, no individual risk factor was significantly associated, although aHRs were numerically higher for positive margins (aHR 3.37, 95% CI 0.54-21.18), head and neck primary (aHR 2.10, 95% CI 0.71-6.18), and tumor >1 cm (aHR 1.56, 95% CI 0.53-4.59).

Each additional risk factor was associated with a significantly higher hazard of any recurrence (local, regional, or distant; aHR 1.40, 95% CI 1.10-1.80; **Supplemental Figure 3**). An additional risk factor was associated with increased regional recurrence (aHR 1.60, 95% CI 1.06-2.41) and distant recurrence (aHR 1.39, 95% CI 1.01-1.90), but not local recurrence (aHR 1.21, 95% CI 0.64-2.31).

### Patients with local recurrence

The clinical course of the 16 patients after a local recurrence (14 after surgery alone, 2 after aRT) is summarized in Figure 3. Nearly all (15/16, 94%) had at least one NCCN risk factor, most commonly a head and neck primary (n=10); 15/16 (94%) had pathologically negative margins. The median time from surgery to first local recurrence was 12 months (range 0.5-114). By the end of follow-up, 8 of 16 patients had died (4 [25%] of MCC), including 1 who had received aRT.

**Figure 3.**
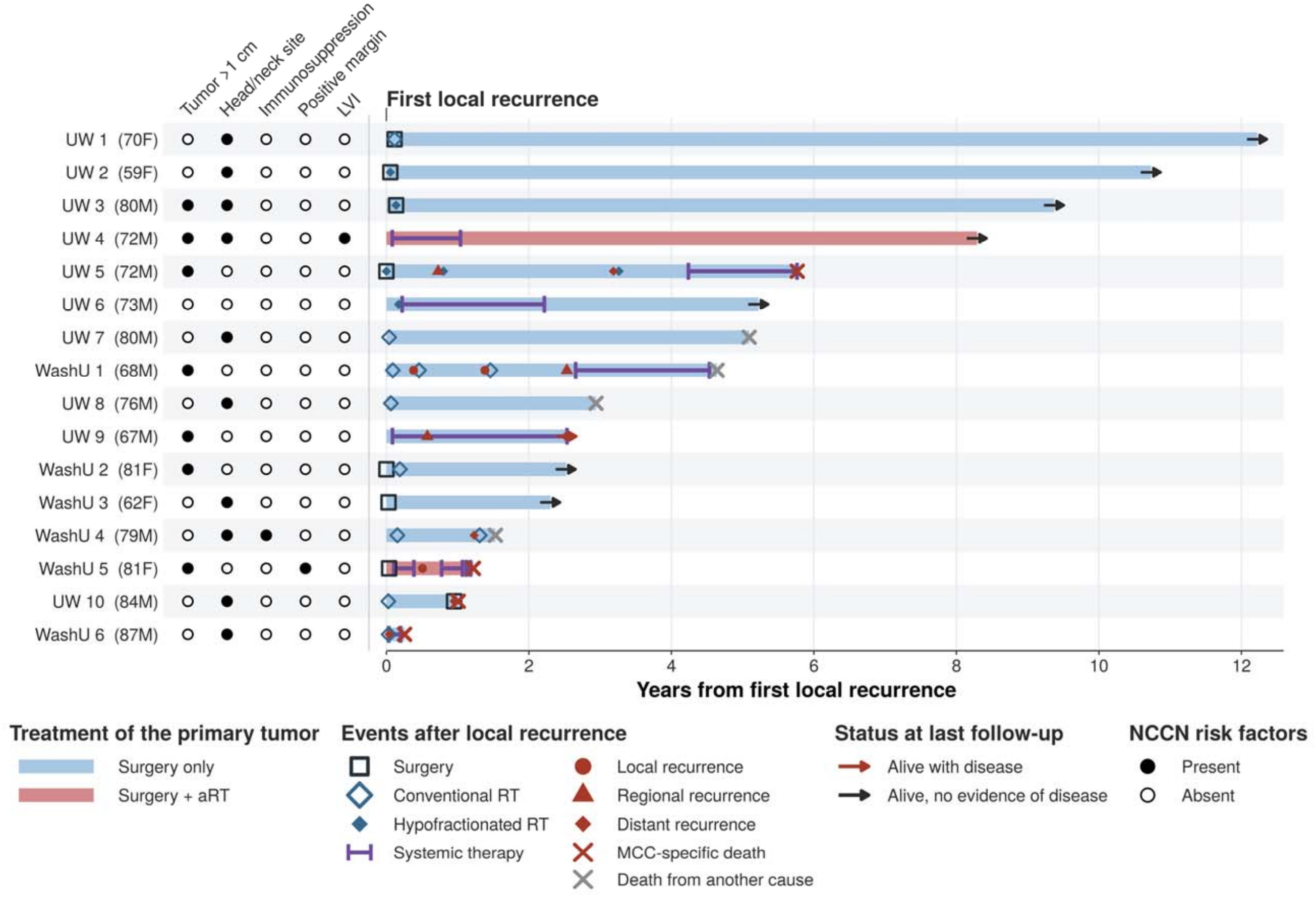
Treatment course of patients with node-negative Merkel cell carcinoma after experiencing a local recurrence after initial surgery ± adjuvant radiotherapy

Salvage of the first local recurrence included radiotherapy (RT) in 12 patients (75%), surgery in 7 (44%), and systemic therapy in 5 (31%; anti-PD-[L]1 in 4, carboplatin/etoposide in 1). Half received multiple modalities, most commonly surgery with RT (n=5). Twelve of the 14 patients initially treated with surgery alone received RT at recurrence. Seven patients (44%) had a further disease recurrence (2 local, 2 regional, and 3 distant), and five ultimately developed distant metastases at a median of 14.8 months after first local recurrence (range 0.5-38.2).

## Discussion

In this three-institution cohort of 359 patients with pathologically node-negative MCC treated with surgery ± adjuvant radiation, aRT was associated with an 87% lower adjusted hazard of local recurrence (3-year adjusted absolute risk 7.3% without vs. 1.2% with aRT; number needed to treat 17). Use of aRT varied more than two-fold across centers (29-68%), reflecting a lack of consensus and allowing us to compare treatment strategies.^17^ Four of the five NCCN risk factors (all except LVI) trended toward higher recurrence risk, supporting their role in deciding whom to radiate. Few factors were significant on their own. However, in exploratory models, risk rose with each additional factor, suggesting that the combination of factors matters more than any specific factor.

Tumor size >1 cm, head and neck primary, profound immunosuppression, and positive margins had aHRs above 1 for most recurrence types. In contrast, LVI showed no association with any recurrence type. Since LVI is strongly associated with sentinel node positivity,^19,20^ patients with positive LVI who also had nodal involvement were upstaged and thus excluded from this cohort, removing many of the patients in whom LVI would otherwise have predicted recurrence.

A primary lesion on the head and neck had increased hazard for local and regional recurrence but a lower one for distant recurrence (aHR 0.79, 95% CI 0.37-1.70). This may reflect the limits of sentinel lymph node biopsy in this region, where Wang et al. reported a 29% failure rate and a 27% false-negative rate.^21^ Nodal disease missed at staging would tend to recur first in the regional nodes, leaving fewer recurrences to first present distantly.

The 1.2% local recurrence rate with aRT in the present study is consistent with the literature, in which local recurrence ranged from 1.8-36% after surgical monotherapy and 0-12% with aRT.^3,4,9–12,15–17,22–26^ The lowest surgical monotherapy rates came from lower-risk cohorts (e.g., primary <2 cm) with shorter follow-up time. In contrast, 85% of our patients had ≥1 NCCN risk factor, which likely explains the intermediate 7.3% rate with surgical monotherapy observed in this cohort. Because rates differ consistently by treatment, future studies should report local recurrence separately for each treatment group.

The benefit of aRT was confined to local control; regional recurrence was not reduced among aRT-treated patients, and distant recurrence was more frequent with aRT. The increased distant recurrence likely reflects selection of higher-risk patients for aRT based on features beyond the five NCCN factors that were adjusted for, such as surgical margin size and viral status. It may also indicate a higher-risk subpopulation whose tumor biology cannot be controlled by local therapy alone and in whom treatment escalation or intensified surveillance should be considered.^27–30^ Given the low absolute risk of local recurrence in stage I-II patients with NCCN risk factors, better patient selection for aRT is needed. Postoperative circulating tumor DNA testing may help identify patients at highest risk of recurrence and most likely to benefit from aRT.^27,28^

The overall low risk of local recurrence could argue against aRT. However, half of patients with local recurrence required multimodal treatment, 12/14 initially treated with surgical monotherapy ultimately received RT, and one in four died of MCC. A less burdensome adjuvant regimen could reconcile the low recurrence risk without aRT with the poor outcomes of those who do recur.^3,16^ Conventional aRT (50-60 Gy in about 25 fractions over five weeks) commonly causes substantial skin reactions, oral mucositis, xerostomia, limb edema, and ocular complications.^31,32^ Single-fraction 8 Gy aRT has been associated with low toxicity and comparable local control in MCC.^3^ Combining narrower margins with lower-dose aRT may maintain local control with less morbidity than wide-margin excision alone or excision followed by conventional aRT. This is especially relevant in the head and neck, where both wide margins and conventional aRT can significantly compromise function, cosmesis, and quality of life.

This study has limitations. Although propensity weighting balanced covariates and time-varying models avoided immortal time bias, unmeasured or unadjusted confounders such as margin width (missing in 85/359 patients), performance status, and viral status may have influenced both treatment selection and outcome.^29^ With only 16 local recurrences, we could not sufficiently test whether the benefit of aRT differed by risk factor. aRT regimens were also heterogeneous, and we could not compare outcomes by dose or fractionation. We did not evaluate survival, as the cohort was not powered for it, though larger registry studies have linked aRT with survival benefit in stage I-II MCC.^13,14^ Finally, only first recurrences were modeled; we partly addressed this by reviewing the later course of all patients with local recurrence.

For MCC without nodal involvement, the hazard of local recurrence was 87% lower with aRT compared to surgical monotherapy. Four of the five NCCN risk factors (all except LVI) trended toward higher recurrence risk, which rose with each additional factor. Although none independently predicted local recurrence, these trends support their continued use in deciding whom to radiate. Local recurrences often required extended multimodal treatment, suggesting that optimizing local control is appropriate in MCC. Along with increasing evidence for lower-dose aRT, these findings provide a framework for future prospective studies to better define which patients benefit most from aRT.

**Supplemental Figure 1.**
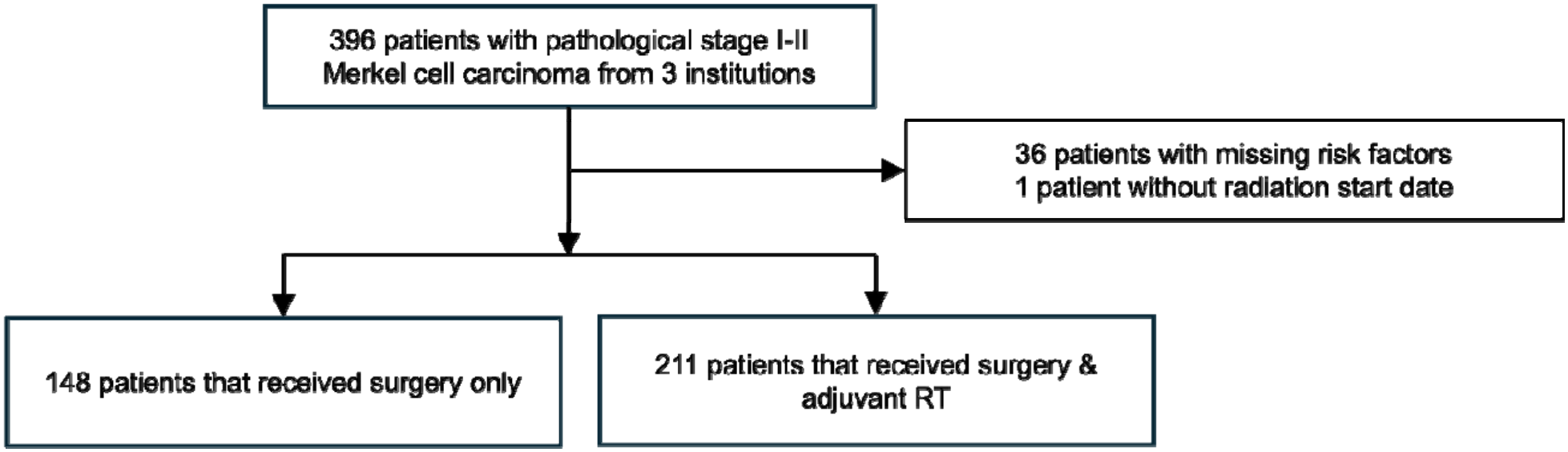
Cohort flow chart

**Supplemental Figure 2.**
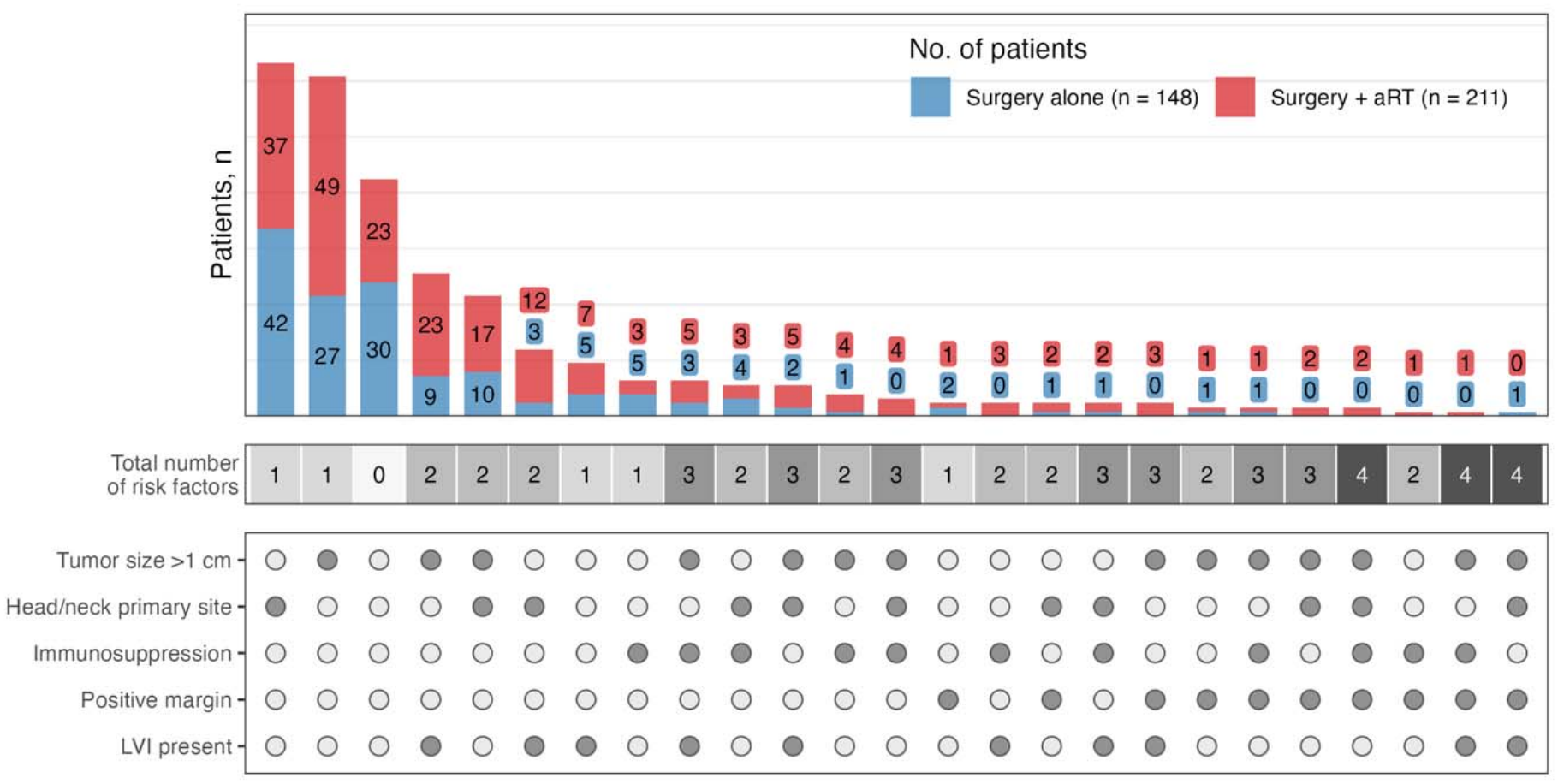
Frequency of National Comprehensive Cancer Network risk factor combinations in the study cohort (N=359).

**Supplemental Figure 3.**
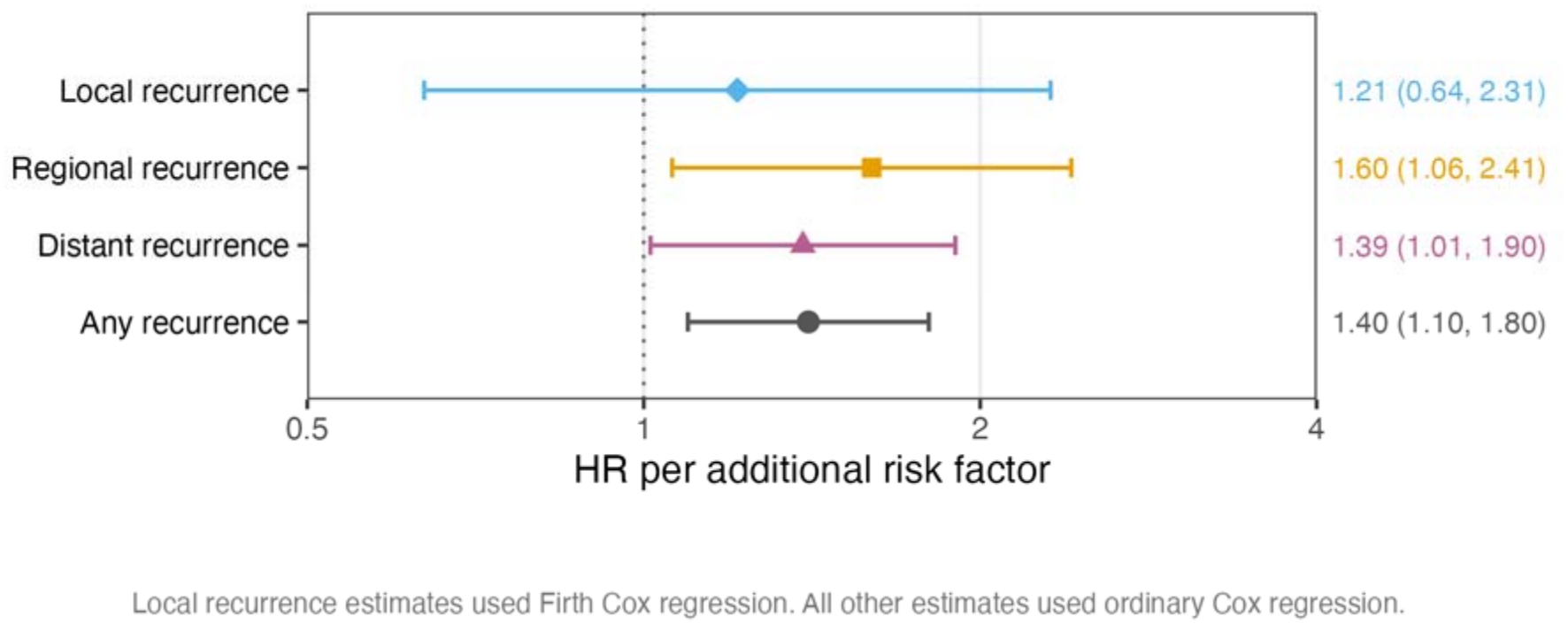
After adjustment, each additional NCCN risk factor is associated with significantly higher risk of any, regional, and distant recurrence, but not local recurrence

Inverse probability of treatment weighting (IPTW)-adjusted local recurrence-free probability by treatment group in patients with Merkel cell carcinoma treated with surgery alone (blue) versus surgery plus adjuvant radiotherapy (red). Curves represent one minus the cumulative incidence of the event of interest, estimated in the weighted pseudo-population; shaded bands are 95% confidence intervals and vertical tick marks denote censored observations. Curves are descriptive and do not account for immortal time bias; adjusted hazard ratios and 3-year absolute risks were estimated from time-varying Cox models in which aRT began at the start of radiation.

Weights were derived from a propensity score model including age, sex, treating institution, and risk factors (tumor >1 cm, head/neck primary site, immunosuppression, positive margins, lymphovascular invasion present); balance was assessed by absolute standardized mean differences (all <0.1). Numbers below the plot are weighted numbers at risk and are therefore non-integer.

Hazard ratios (HRs) and 95% confidence intervals (CIs) from multivariable Cox models fit separately for each recurrence type (local, regional, distant, and any). Each model included aRT and all five NCCN risk factors together (primary tumor size >1 cm, head/neck primary, immunosuppression, positive margin, lymphovascular invasion), with further adjustment for age, sex, and treating institution. aRT is shown in a separate panel for readability only; estimates in both panels come from the same model for each recurrence type and are mutually adjusted. HRs are displayed on a log scale.

aRT: adjuvant radiotherapy; NCCN: National Comprehensive Cancer Network.

Swimmer plot of the 16 patients with a local recurrence after initial surgery alone (n=14) or surgery plus aRT (n=2). Each row represents one patient, labeled by institution with age at diagnosis and sex. Bar color indicates treatment of the primary tumor (blue for surgery alone, red for surgery plus aRT). Bars begin at the first local recurrence (time 0) and end at death or last follow-up. Filled circles at left indicate NCCN risk factors present at diagnosis, and open circles indicate factors that were absent. Radiotherapy is shown as a single marker at the first dose. Systemic therapy is shown as a bar from start to stop when both dates were recorded, and otherwise as a tick at initiation. Arrows indicate patients alive at last follow-up.

UW 5 had a regional recurrence treated with single-fraction radiotherapy, then bone, brain, and nodal metastases managed with serial single-fraction radiotherapy to each new site, and finally pembrolizumab, dying of Merkel cell carcinoma at 5.8 years. WashU 1 had two further local recurrences on the leg, each treated with radiotherapy, then multifocal in-transit nodules treated with nearly two years of pembrolizumab, dying of other causes at 4.6 years. UW 9 had a regional in-transit recurrence treated with clinical trial immunotherapy and later distant nodal disease, remaining alive with disease at 2.5 years. WashU 5 had a second local recurrence treated with atezolizumab and an interleukin-7 agonist on trial, then ipilimumab with nivolumab, dying of Merkel cell carcinoma at 15 months. WashU 4 developed brain metastases treated with definitive radiotherapy, with imaging response, and died of other causes at 18 months. UW 10 developed regional and distant disease treated with neck dissection before transitioning to hospice, dying of Merkel cell carcinoma at 12 months. WashU 6 had distant metastases detected at the time of local recurrence and was treated with radiotherapy and pembrolizumab, progressing on therapy and dying of Merkel cell carcinoma at 3 months.

aRT: adjuvant radiotherapy; LVI: lymphovascular invasion; MCC: Merkel cell carcinoma; NCCN: National Comprehensive Cancer Network; RT: radiotherapy.

UpSet plot of each observed combination of the five NCCN risk factors (tumor size >1 cm, head/neck primary site, immunosuppression, positive margin, and LVI). Each column represents one combination: filled circles in the bottom matrix indicate the risk factors present, and the middle row gives the total number of risk factors (darker shading indicates more risk factors). Stacked bars show the number of patients with each combination treated with surgery alone (blue) or surgery plus aRT (red); the number of patients in each treatment group is labeled separately on each bar. Columns are ordered by decreasing frequency. Overall, 306 patients (85%) had ≥1 risk factor and 53 (15%) had none. aRT: adjuvant radiotherapy; LVI: lymphovascular invasion; NCCN: National Comprehensive Cancer Network.

Adjusted time-varying Cox model included age, sex, treating institution, adjuvant radiotherapy, and total number of risk factors as a continuous variable. Total number of risk factors is the count of NCCN risk factors present (0-5: primary tumor >1 cm, head and neck site, immunosuppression, LVI, positive margin). Its HR is the relative increase in hazard for each additional risk factor, holding the other covariates fixed, and the effect compounds multiplicatively. For example, for any recurrence (HR 1.40 per factor), a patient with 2 risk factors has about 1.40² ≈ 2.0 times the hazard of a patient with none, and a patient with 3 has about 1.40³ ≈ 2.7 times. HRs are displayed on a log scale.

HR: hazard ratio; CI: confidence interval; LVI: lymphovascular invasion; NCCN: National Comprehensive Cancer Network.

## IRB approval status

The study protocol was reviewed and approved by the Institutional Review Boards at University of Washington/Fred Hutch Cancer Center IRB #6585, Stanford University IRB #61461, and Washington University in St. Louis IRB #202306085, ensuring compliance with the Helsinki Declaration’s ethical principles.

## ClinicalTrials.gov (or equivalent) listing (if applicable)

not applicable

### Patient consent on file

Consent for the publication of recognizable patient photographs or other identifiable material was obtained by the authors and included at the time of article submission to the journal stating that all patients gave consent with the understanding that this information may be publicly available.

### Reprint requests

Lisa Zaba, MD, PhD

## Data Availability

All data produced in the present study are available upon reasonable request to the authors.

## Acknowledgements

Merkel Cell Carcinoma Collaborative (MC3) Institute for infrastructural support.

## Access to data and data analysis

Paul Nghiem and Lisa Zaba had full access to all the data in the study and take responsibility for the integrity of the data and the accuracy of the data analysis.

## Author contributions

Peter Y. Ch’en – data collection, concepts, writing, review, administrative

Aubriana McEvoy – data collection, supervision, concepts, editing, review

Ningxin Ma – statistical analysis, writing

Daniel S. Hippe – statistical analysis, writing

Jack Kollings – review

Marcus Curlin – data collection

Ben Gratz – review

Tomas Bencomo – review

Meliea Chiu – review

Tomoko Akaike – review

Katherine M. Jackson – review

Kent Wallner – review

Paul Nghiem – conceptualization, supervision, writing/editing, review

Lisa Zaba – conceptualization, supervision, writing/editing, review

## References

1. Paulson KG, et al. Merkel cell carcinoma: Current us incidence and projected increases based on changing demographics. J Am Acad Dermatol. Mar 2018;78(3):457–463.e2. doi:10.1016/j.jaad.2017.10.028

2. McEvoy AM, et al. Recurrence and mortality risk of merkel cell carcinoma by cancer stage and time from diagnosis. JAMA Dermatol. Apr 1 2022;158(4):382–389. doi:10.1001/jamadermatol.2021.6096

3. Huynh ET, et al. One dose of adjuvant 8 gray postoperative radiotherapy for merkel cell carcinoma excised with narrow margins: Low toxicity and comparable efficacy to conventional radiotherapy. J Am Acad Dermatol. Jul 20 2026;doi:10.1016/j.jaad.2026.07.041

4. Kavanagh FG, et al. Local recurrence following complete surgical excision of primary merkel cell carcinoma. Annals of Surgical Oncology. 2026/07/01 2026;33(7):6681–6690. doi:10.1245/s10434-025-18670-2

5. Ardoin A, et al. Mohs vs. Wide local excision for early-stage (ajcc 0-ii) cutaneous head and neck melanoma: A meta-analysis. Head Neck. Dec 2026;48(12):3514–3526. doi:10.1002/hed.70511

6. van Lee CB, et al. Recurrence rates of cutaneous squamous cell carcinoma of the head and neck after mohs micrographic surgery vs. Standard excision: A retrospective cohort study. Br J Dermatol. Aug 2019;181(2):338–343. doi:10.1111/bjd.17188

7. van Loo E, et al. Surgical excision versus mohs’ micrographic surgery for basal cell carcinoma of the face: A randomised clinical trial with 10 year follow-up. Eur J Cancer. Nov 2014;50(17):3011–20. doi:10.1016/j.ejca.2014.08.018

8. Thomson J, et al. Interventions for basal cell carcinoma of the skin. Cochrane Database of Systematic Reviews. 2020;(11)doi:10.1002/14651858.CD003412.pub3

9. Ghadjar P, et al. The essential role of radiotherapy in the treatment of merkel cell carcinoma: A study from the rare cancer network. Int J Radiat Oncol Biol Phys. Nov 15 2011;81(4):e583–91. doi:10.1016/j.ijrobp.2011.05.028

10. Alexander NA, et al. Increased risk of recurrence and disease-specific death following delayed postoperative radiation for merkel cell carcinoma. J Am Acad Dermatol. Feb 2024;90(2):261–268. doi:10.1016/j.jaad.2023.07.1047

11. Strom T, et al. Radiation therapy is associated with improved outcomes in merkel cell carcinoma. Annals of Surgical Oncology. 2016/10/01 2016;23(11):3572–3578. doi:10.1245/s10434-016-5293-1

12. Petrelli F, et al. Adjuvant radiotherapy for merkel cell carcinoma: A systematic review and meta-analysis. Radiotherapy and Oncology. 2019;134:211–219. doi:10.1016/j.radonc.2019.02.015

13. Bhatia S, et al. Adjuvant radiation therapy and chemotherapy in merkel cell carcinoma: Survival analyses of 6908 cases from the national cancer data base. JNCI: Journal of the National Cancer Institute. 2016;108(9)doi:10.1093/jnci/djw042

14. Wong WG, et al. Survival benefit of guideline-concordant postoperative radiation for local merkel cell carcinoma. J Surg Res. Oct 2021;266:168–179. doi:10.1016/j.jss.2021.03.062

15. Frohm ML, et al. Recurrence and survival in patients with merkel cell carcinoma undergoing surgery without adjuvant radiation therapy to the primary site. JAMA Dermatology. 2016;152(9):1001–1007. doi:10.1001/jamadermatol.2016.1428

16. Dykstra M, et al. Adjuvant single-fraction radiotherapy to the resected primary tumor site and stage iiia regional disease results in high locoregional control in merkel cell carcinoma in a single-institution retrospective study. J Am Acad Dermatol. Jun 2025;92(6):1438–1439. doi:10.1016/j.jaad.2025.01.099

17. Miller DM, et al. Local recurrence after excision of merkel cell carcinoma: What do we actually know, and what should we do next? Journal of Cutaneous Oncology. 2026;4(2)doi:10.59449/joco.2026.07.16

18. National Comprehensive Cancer Network. Nccn clinical practice guidelines in oncology (nccn guidelines®): Merkel cell carcinoma. Version 2.2026. 2025;

19. Maloney NJ, et al. Online risk calculator and nomogram for predicting sentinel lymph node positivity in merkel cell carcinoma. J Am Acad Dermatol. Sep 2023;89(3):621–623. doi:10.1016/j.jaad.2023.05.042

20. Maloney NJ, et al. Prognostic value of lymphovascular invasion in early-stage merkel cell carcinoma: A retrospective analysis in the national cancer database. J Am Acad Dermatol. Jul 2022;87(1):176–178. doi:10.1016/j.jaad.2021.07.018

21. Wang SY, et al. Accuracy of sentinel lymph node biopsy to predict nodal metastasis in head and neck merkel cell carcinoma. JAMA Otolaryngol Head Neck Surg. Mar 1 2026;152(3):313–322. doi:10.1001/jamaoto.2025.5211

22. Veness MJ, et al. Merkel cell carcinoma: Improved outcome with adjuvant radiotherapy. ANZ J Surg. May 2005;75(5):275–81. doi:10.1111/j.1445-2197.2005.03353.x

23. Harrington C, Kwan W. Radiotherapy and conservative surgery in the locoregional management of merkel cell carcinoma: The british columbia cancer agency experience. Ann Surg Oncol. Feb 2016;23(2):573–8. doi:10.1245/s10434-015-4812-9

24. Takagishi SR, et al. Postoperative radiation therapy is associated with a reduced risk of local recurrence among low risk merkel cell carcinomas of the head and neck. Adv Radiat Oncol. Oct–Dec 2016;1(4):244–251. doi:10.1016/j.adro.2016.10.003

25. Tarabadkar ES, et al. Narrow excision margins are appropriate for merkel cell carcinoma when combined with adjuvant radiation: Analysis of 188 cases of localized disease and proposed management algorithm. J Am Acad Dermatol. Feb 2021;84(2):340–347. doi:10.1016/j.jaad.2020.07.079

26. Boyer JD, et al. Local control of primary merkel cell carcinoma: Review of 45 cases treated with mohs micrographic surgery with and without adjuvant radiation. J Am Acad Dermatol. Dec 2002;47(6):885–92. doi:10.1067/mjd.2002.125083

27. Akaike T, et al. Circulating tumor DNA level is associated with time to clinical recurrence in merkel cell carcinoma: Implications for patient management. J Am Acad Dermatol. Oct 10 2025;doi:10.1016/j.jaad.2025.10.032

28. Akaike T, et al. Circulating tumor DNA assay detects merkel cell carcinoma recurrence, disease progression, and minimal residual disease: Surveillance and prognostic implications. J Clin Oncol. Sep 10 2024;42(26):3151–3161. doi:10.1200/JCO.23.02054

29. Gunnell L, et al. Polyomavirus antibodies for merkel cell carcinoma recurrence detection. JAMA Dermatol. Nov 1 2025;161(11):1132–1139. doi:10.1001/jamadermatol.2025.3155

30. Thakuria M, et al. Ctdna or merkel virus antibodies for surveillance of merkel cell carcinoma recurrence. JAMA Dermatol. Jul 8 2026;doi:10.1001/jamadermatol.2026.2153

31. Jouary T, et al. Adjuvant prophylactic regional radiotherapy versus observation in stage i merkel cell carcinoma: A multicentric prospective randomized study. Ann Oncol. Apr 2012;23(4):1074–80. doi:10.1093/annonc/mdr318

32. Wang K, Tepper JE. Radiation therapy-associated toxicity: Etiology, management, and prevention. CA Cancer J Clin. Sep 2021;71(5):437–454. doi:10.3322/caac.21689

33. Bierma MM, et al. Postoperative radiation therapy is indicated for “low-risk” pathologic stage i merkel cell carcinoma of the head and neck region but not for other locations. Adv Radiat Oncol. Feb 2024;9(2):101364. doi:10.1016/j.adro.2023.101364

